# Sensorimotor-based digital phenotyping of severity and specificity in autistic and schizotypal traits and states

**DOI:** 10.64898/2026.12.13.26370383

**Authors:** Takuji Hayashi, Chisa Hasegawa

**Affiliations:** Graduate School of Education, The University of Tokyo; UTokyo Sports Science Initiative, The University of Tokyo

**Keywords:** Visuomotor adaptation, Autistic traits, Schizotypal traits, Transdiagnostic dimensions, Longitudinal analysis, Digital phenotyping

## Abstract

Preventive mental health requires scalable, objective tools to track subtle neurobehavioral shifts before clinical impairment emerges. Although autistic and schizotypal traits partially overlap, whether basic sensorimotor behavior can dissociate them across and within individuals remains unclear. Here, we deployed a brief, web-based visuomotor reaching task across cross-sectional and longitudinal cohorts comprising hundreds of non-clinical adults. Combining principal component analysis with orthogonal decomposition of standardized autistic and schizotypal questionnaire scores into general Severity and phenotypic Specificity, we uncovered a functional and temporal dissociation. Across individuals, generalized motor control reflected Severity, whereas error-dependent adaptation distinguished Specificity. Within individuals, however, Severity remained behaviorally static, whereas shifts in Specificity covaried with different adaptation dimensions than those identified cross-sectionally and with baseline-dependent motor control changes, yielding substantially stronger explanatory power. These nonergodic relationships across traits and states establish a scalable foundation for longitudinal, preventive digital phenotyping in everyday settings.

## Introduction

Autism spectrum disorder (ASD) and schizophrenia (SZ) have traditionally been conceptualized as distinct psychiatric diagnostic categories^1^. However, emerging clinical and neurobiological evidence highlights substantial overlap between the two, revealing shared phenotypic features, such as social-communicative difficulties and atypical sensory processing, as well as common underlying neurophysiological and genetic architectures^2–6^. Furthermore, related autistic and schizotypal characteristics are not confined to clinical populations but are distributed dimensionally across the general population^7,8^, where overlapping features between the two domains have also been observed^9^. Because of this shared etiological and phenotypic overlap, dissociating the specific characteristics unique to ASD or SZ from a general severity of atypical psychiatric features remains a critical challenge for both clinical differentiation and mechanistic research. To untangle these overlapping profiles, investigating how these continuous traits manifest in fundamental cognitive functions—such as basic sensorimotor control—provides a critical window into identifying their distinct behavioral signatures.

Motor abnormalities, ranging from everyday difficulties in posture, balance, and coordination to deficits in experimental tasks, are observed across neuropsychiatric conditions, including ASD^10^ and SZ^11^, but the underlying mechanisms appear heterogeneous. In ASD, reaching and sensorimotor adaptation studies have suggested atypical sensitivity to sensory prediction errors, with heightened sensitivity to proprioceptive errors and reduced adaptation to visual errors^12–14^. ASD has also been associated with slower visuomotor adaptation and greater trial-to-trial movement variability^15–17^. In SZ, patients likewise show abnormalities in sensorimotor adaptation, including slower adaptation, larger movement errors, and deficits in both explicit and implicit adaptation^18^, alongside slower and more variable reaction times^19,20^. Crucially, abnormalities in SZ have also been linked to impaired prediction of the sensory consequences of self-generated actions, consistent with dysfunction of forward-model-based sensorimotor prediction^21^. Thus, although ASD and SZ share alterations in sensorimotor control and behavioral consistency, their motor phenotypes may differ in the relative contribution of sensory error processing, motor timing, and adaptation dynamics. Consistent with this dimensional perspective, individual differences in autistic and schizotypal traits have also been associated with variation in sensorimotor control in non-clinical populations^22–24^.

Although ASD- and SZ-related characteristics show substantial longitudinal stability, increasing evidence indicates that their expression can also vary within individuals over time. In ASD, longitudinal research has revealed heterogeneous developmental trajectories, with individuals showing different patterns of increasing, decreasing, or relatively stable autistic characteristics^25^. Recent lifespan perspectives also emphasize the heterogeneity of ASD manifestations and outcomes across development^26^. In SZ, the clinical course is likewise heterogeneous, with symptoms and functional characteristics varying across illness stages^27^. For example, longitudinal studies of neurological soft signs have documented fluctuations in measures traditionally considered trait-like, particularly in motor-related domains^28^. Thus, although stable individual differences are clearly present, these findings suggest that ASD- and SZ-related characteristics may also contain time-varying components.

These considerations raise the question of whether the relationship between ASD- and SZ-related traits and basic behavior reflects stable differences between individuals or also varies within individuals over time. Cross-sectional associations can identify whether individuals who differ in autistic or schizotypal traits also differ in motor behavior, but they cannot determine whether changes in these traits are accompanied by corresponding changes in behavior within the same individual. Longitudinal assessment provides a complementary approach by specifically capturing these within-person dynamics. Here, we therefore examined both cross-sectional and longitudinal associations between basic motor behavior and autistic and schizotypal traits and states, quantified by the Autism-Spectrum Quotient (AQ) and Schizotypal Personality Questionnaire (SPQ), respectively, in a non-clinical population. By examining both between-person associations and within-person changes over time, we sought to determine whether the relationship between these neurobehavioral traits and motor behavior extends beyond stable individual differences to time-varying associations within individuals.

## Results

In this study, we aimed to identify a behavioral signature associated with autistic and schizotypal traits. We conducted an online experiment in which participants completed a reaching movement task and questionnaires, with some completing at least two sessions (Figure 1a). We performed both cross-sectional and longitudinal analyses to examine the relationship between behavioral variables and questionnaire scores across and within individuals, respectively.

**Figure 1.**
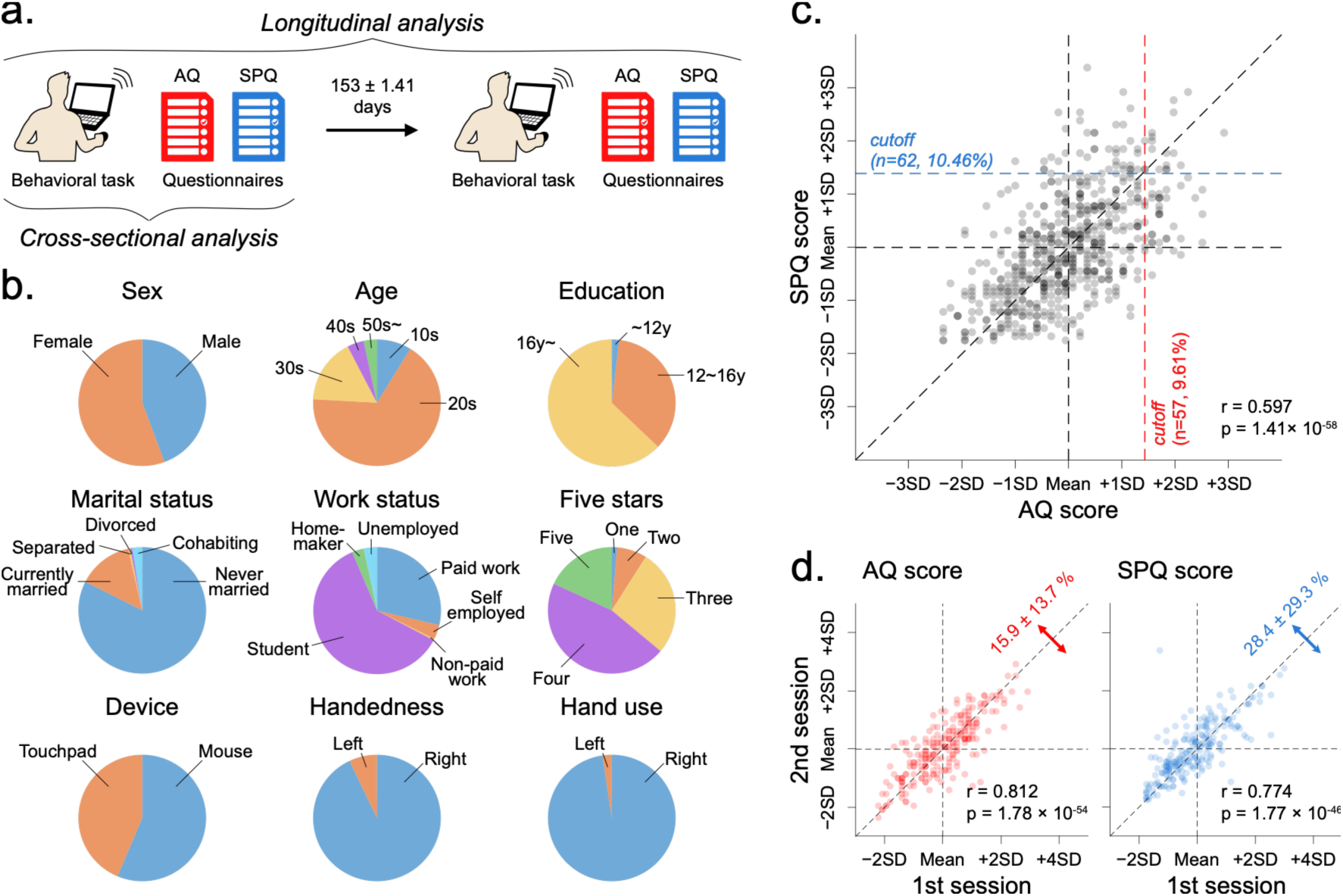
a, Overview of the online experimental protocol. Participants completed a web-based visuomotor reaching task followed by self-report questionnaires assessing autistic (AQ) and schizotypal (SPQ) traits in the cross-sectional cohort (N = 593). A subset of participants (n = 227) completed a second identical session approximately five months later (153 ± 1.41 days, mean ± S.D.) for longitudinal within-individual analysis. b, Demographic and experimental setup distributions of the cross-sectional sample, including sex, age, years of education, marital status, work status, subjective rating (Five stars), input device, handedness, and hand used for the task. c, Cross-sectional association between standardized AQ and SPQ scores (r = 0.597). Each dot represents an individual participant. Vertical red and horizontal blue dashed lines indicate established screening cutoffs for the AQ (≥ 33; n = 57, 9.61%) and SPQ (≥ 41; n = 62, 10.46%), respectively. Black dashed lines denote the sample means (0 S.D.) and the diagonal identity line. d, Longitudinal (in)stability of standardized AQ (left; r = 0.812) and SPQ (right; r = 0.774) scores between the first and second sessions. Inset values indicate the mean within-individual percentage change (± S.D.) across sessions (AQ: 15.9 ± 13.7%; SPQ: 28.4 ± 29.3%).

## (1) Participant characteristics

A total of 593 participants (263 males and 330 females, ages 18–69) completed the online experiment and were included in the cross-sectional analysis. Participants were subsequently invited to perform the tasks again for the longitudinal analysis. Of the original cohort, 227 participants (85 males and 142 females, ages 18–69) completed the experiment two or more times, with an interval of 146 ± 2.31 days (mean ± SEM) between consecutive sessions. Detailed participant demographics, including educational level, marital status, and employment status, are summarized in Figure 1b.

## (2) Distribution and within-individual variability of AQ and SPQ scores

In each session, participants completed the Japanese versions of the Autism-Spectrum Quotient (AQ^29,30^) and the Schizotypal Personality Questionnaire (SPQ^31,32^), reflecting their experiences and tendencies over the past month. The AQ consists of 50 items rated on a 4-point scale, and the SPQ consists of 74 items rated on a 2-point scale. To calculate the total scores, responses were binarized: after adjusting for reverse-scored items, trait-indicative responses were assigned 1 point and all others 0 points, yielding maximum possible scores of 50 for the AQ and 74 for the SPQ.

For the initial session (used in the cross-sectional analysis), the median scores and 90% confidence intervals (CIs) were 22 [10, 35] for the AQ and 22 [3, 46] for the SPQ (Figure 1c). Based on established cutoff scores, 33 for the AQ^29^ and 41 for the SPQ^31^, 9.61% and 10.46% of our healthy sample met the criteria for high autistic and schizotypal traits, respectively. These proportions were broadly comparable to those reported in previous studies of non-clinical populations^29–32^, suggesting that the distributions of autistic and schizotypal traits in our sample are representative of broader healthy cohorts.

In the longitudinal analysis, participants completed up to multiple sessions. To examine the effect of within-individual state changes, we selected the first two sessions for each participant and found that the scores were highly consistent across individuals (AQ: r = 0.81, p < 0.001; SPQ: r = 0.77, p < 0.001; Figure 1d). However, they inherently exhibited within-individual fluctuations, showing a mean absolute difference of 3.62 points (15.9 ± 13.7%) for the AQ and 6.07 points (28.4 ± 29.3%) for the SPQ between the 1st and 2nd sessions (Figure 1d). This raises the intriguing possibility that AQ and SPQ scores capture not only stable traits, as conventionally assumed, but also state-like temporal fluctuations within individuals.

Importantly, AQ and SPQ scores were positively correlated in our sample (r = 0.60, p < 0.001; Figure 1c). This correlation likely occurs because some items capture overlapping phenotypic features, and because ASD and SZ share common neurophysiological and genetic factors^2–6^. Because of this overlap, dissociating the specific behavioral contributions of AQ and SPQ traits is analytically challenging. To address this issue, we performed an additional analysis to isolate these scores (see Results Section (5)).

## (3) Adaptive responses and the other kinematic features from online reaching movement task

In each session, participants completed an online behavioral task designed to emulate a standard laboratory-based visuomotor rotation reaching task^33–37^. Participants used their own commercial input devices (e.g., a mouse or touchpad) to perform the custom browser-based task on their personal computers (Figure 2a). They were required to control a screen cursor to reach from a central starting position to a target located straight ahead. To assess motor adaptation, the cursor motion was unpredictably perturbed either clockwise (CW) or counter-clockwise (CCW) relative to the hand movement on every trial. The applied visuomotor rotations were ±45°, ±15°, ±5°, or 0°, with one of these angles randomly selected in each trial (Figure 2b). We quantified the trial-by-trial adaptive response to a given perturbation trial as the difference in movement direction, measured at the midpoint of the target distance, between the immediately subsequent trial and the preceding trial. Because the adaptive responses to CW and CCW perturbations were highly correlated, particularly for larger perturbations (+45° vs. −45°: r = −0.58, p < 0.001; +15° vs. −15°: r = −0.44, p < 0.001; +5° vs. −5°: r = −0.01, p = 0.790, Figure 2c), we collapsed the data across perturbation directions for subsequent analyses. Additionally, to further characterize general movement behaviors, we computed early-phase time (EPT), defined as the time from the go cue to the midpoint of the target distance, and late-phase time (LPT), defined as the time from the midpoint to the target hit. We calculated both the mean and the coefficient of variation (CV) for EPT and LPT across all trials in each session.

**Figure 2.**
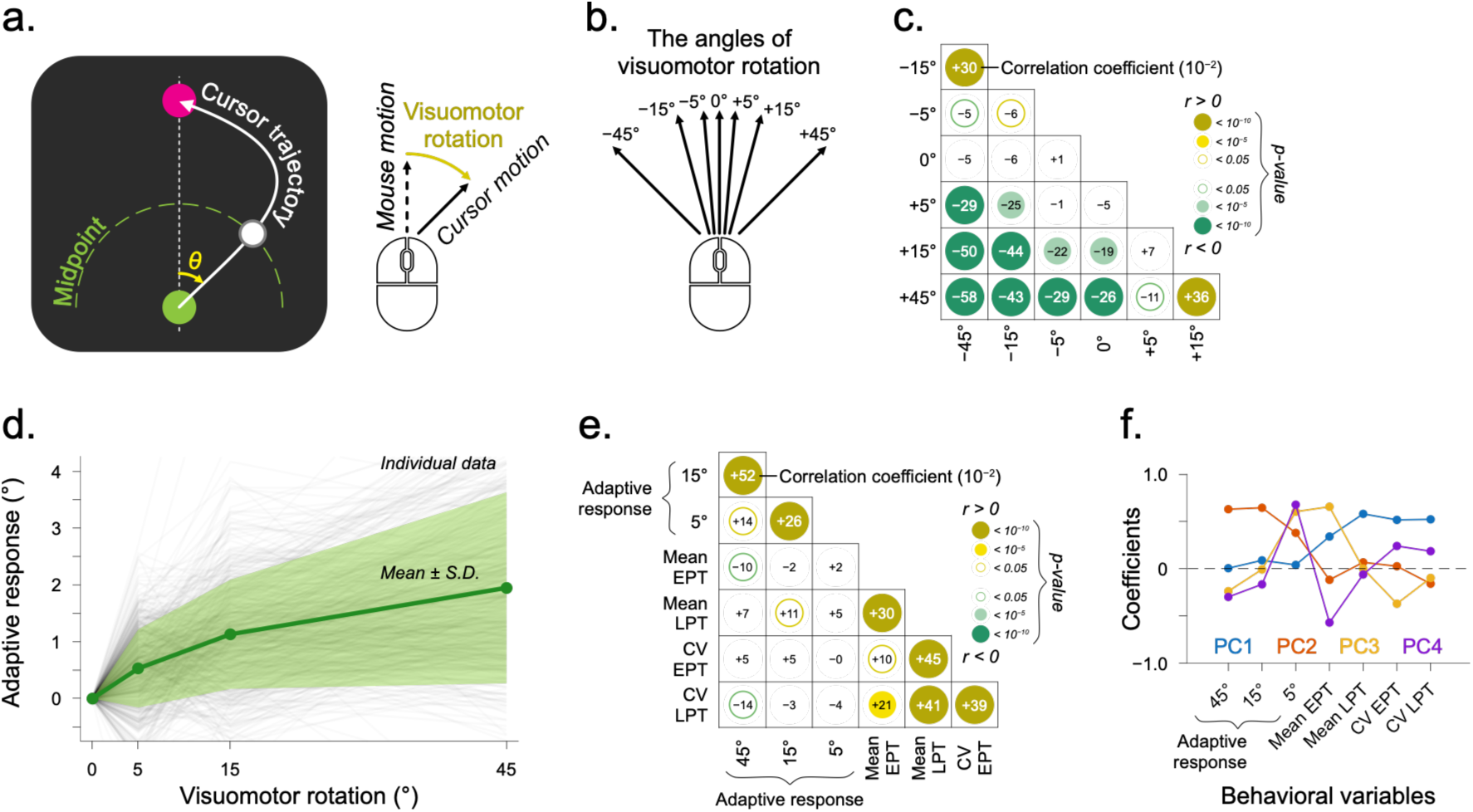
a, Schematic of the web-based visuomotor reaching task. Participants moved a cursor (white circle) from a start position (green circle) to a target (magenta circle). Movement direction (θ) was quantified at the midpoint of the reach (dashed green arc). b, Visuomotor rotation perturbations. On each trial, cursor motion was rotated relative to mouse or touchpad motion by one of seven pseudo-randomly presented angles (−45°, −15°, −5°, 0°, +5°, +15°, or +45°). c, Pairwise correlation matrix of single-trial adaptive responses across the seven perturbation angles. Values represent correlation coefficients (× 10^−2^). Circle color and fill indicate the direction (r > 0, yellow; r < 0, green) and statistical significance (p < 0.05, open circles; p < 10^−5^, light filled circles; p < 10^−10^, dark filled circles) of each correlation, showing symmetric opposing responses to clockwise and counterclockwise rotations. d, Signed-averaged adaptive response as a function of perturbation magnitude (0°, 5°, 15°, and 45°). Thin gray lines represent individual participants, and the solid green line with shaded area indicates the group mean ± S.D. e, Pairwise correlation matrix among the seven extracted behavioral variables: adaptive responses (45°, 15°, and 5°), mean early and late phase times (Mean EPT, Mean LPT), and their coefficients of variation (CV EPT, CV LPT). Formatting follows c, illustrating distinct clustering between adaptation and kinematic variables. f, PCA loadings (coefficients) of the first four principal components (PC1–PC4) across the seven behavioral variables. PC1 primarily captures kinematic variables, PC2 captures overall adaptation magnitude, and PC3 and PC4 capture error-size-dependent adaptation gradients covarying positively and negatively with Mean EPT, respectively.

The adaptive responses observed in this online setting were consistent with those reported in previous in-person laboratory studies^33–37^. As the size of the visuomotor rotation increased, the magnitude of the adaptive response increased monotonically, though non-linearly (Figure 2d). Interestingly, we found a strong positive correlation between adaptations to the 45° and 15° rotations (r = 0.52, p < 0.001), but a notably weaker correlation between the 45° and 5° adaptations (r = 0.14, p = 0.001), indicating a dissociation in error processing based on perturbation size (Figure 2e). These findings suggest that adaptive responses to small and large perturbations reflect distinct underlying mechanisms, presumably the implicit and explicit components of motor adaptation^38^.

We also observed strong positive correlations among the kinematic variables (mean EPT, mean LPT, CV EPT, and CV LPT), whereas little to no relationship was found between these kinematic variables and the adaptive responses (Figure 2e). This distinct clustering motivated us to appropriately integrate these behavioral variables to extract more robust, latent features representing individual motor control and learning capabilities. Given that individual variables likely stem from common underlying sources, we conducted a principal component analysis (PCA) on the seven behavioral variables, effectively reducing the independent measurement noise inherent in online digital assessments. We found that the first two principal components successfully isolated these clusters: PC1 primarily captured the combined kinematic variables, while PC2 represented the overall adaptive responses. More interestingly, PC3 and PC4 captured a differential weighting—or gradation—of adaptive responses based on error size, contrasting the responses to 5° (more implicit) and 45° (more explicit) perturbations. Furthermore, these specific adaptation gradients covaried with the time dedicated to initial feedforward planning and execution (mean EPT), showing positive and negative associations in PC3 and PC4, respectively (Figure 2f). Because individual differences in movement timing, adaptation magnitude, and their interplay have been well documented in previous visuomotor adaptation studies, these patterns support the behavioral validity of the extracted PCA structure^38–40^. All other PC structures and their explained variances are detailed in Supplementary Figure 1. These resulting PC scores were subsequently used in our regression models to provide a robust, noise-reduced behavioral signature.

## (4) Cross-sectional and longitudinal relationships between questionnaire scores and behavioral variables

While raw kinematic variables may suffer from independent measurement noise in online digital assessments, our PCA successfully extracted these metrics into robust, latent behavioral signatures. To comprehensively investigate how these sensorimotor signatures relate to autistic and schizotypal traits, we performed multiple linear regression analyses predicting the AQ and SPQ scores from the seven behavioral PCs, along with demographic covariates (age, sex, and device type). Importantly, all continuous predictor and response variables were standardized (Z-scored) prior to the regression analyses to yield comparable standardized coefficients (Standardized β). To avoid overfitting and construct the most parsimonious models, we applied a stepwise variable selection procedure, retaining only the predictors and their interactions that significantly contributed to the models.

In the cross-sectional analysis, the optimized regression model for the AQ score retained only age as a significant predictor (Standardized β = −0.106, 95% CI [−0.187, −0.026], t = −2.60, p = 0.010), with the overall model showing a significant fit (F(1, 591) = 6.74, p = 0.010, Adjusted R^2^ = 0.010, Figure 3a). This suggests that within our healthy cohort, higher autistic traits are primarily indicated by a younger age rather than distinct behavioral signatures. In contrast, the optimized model predicting the SPQ score was highly significant (F(4, 588) = 5.29, p < 0.001, Adjusted R^2^ = 0.028, Figure 3a) and revealed a complex behavioral profile. The selection process identified PC1 (β = 0.116 [0.036, 0.196], t = 2.85, p = 0.005), PC2 (β = −0.083 [−0.163, −0.003], t = −2.02, p = 0.043), PC4 (β = 0.113 [0.032, 0.194], t = 2.74, p = 0.006), and crucially, a significant interaction between PC1 and PC4 (β = −0.096 [−0.179, −0.013], t = −2.26, p = 0.024). This contrast indicates that schizotypal traits are characterized not only by generalized kinematic slowing and increased variability (PC1) and reduced overall adaptation (PC2), but also by a distinct interplay between implicit learning and initial feedforward planning and execution, where shortened planning times are coupled with a heightened sensitivity to small perturbations and diminished responses to large errors (PC4). Furthermore, the significant interaction implies that the relationship between these kinematic characteristics and schizotypal traits is modulated by the individual’s specific profile of error-dependent adaptation.

**Figure 3.**
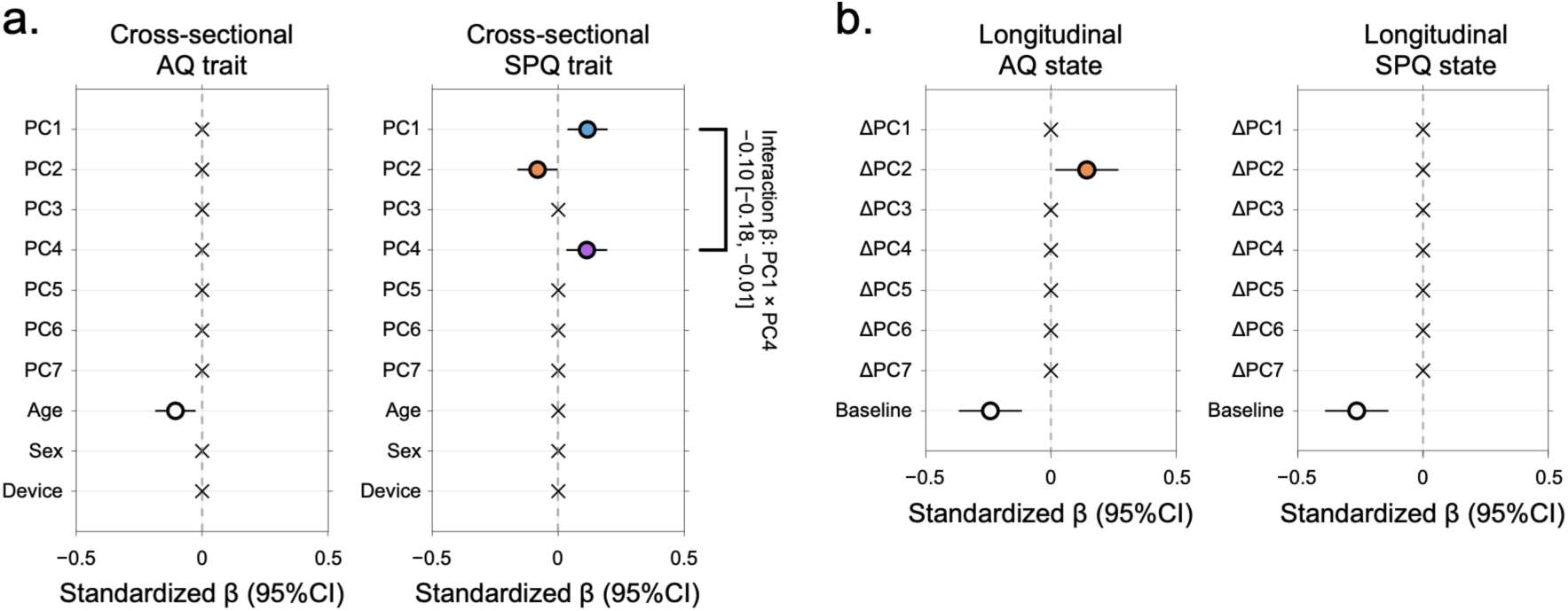
a, Coefficient plots for cross-sectional stepwise linear regression models predicting AQ trait (left) and SPQ trait (right) from the seven sensorimotor principal components (PC1–PC7) and covariates (Age, Sex, and Device). Open circles and horizontal error bars represent standardized regression coefficients (β) and 95% confidence intervals (95% CI) for predictors retained by stepwise selection, whereas crosses indicate excluded predictors. Vertical dashed lines denote β = 0. In the SPQ trait model, the retained interaction term is annotated alongside its standardized β and 95% CI. b, Coefficient plots for longitudinal stepwise linear regression models predicting within-individual changes in AQ state (left) and SPQ state (right) from changes in sensorimotor principal components (ΔPC1–ΔPC7) and baseline questionnaire scores (Baseline). Formatting follows a.

To advance this investigation beyond static individual differences, we next examined whether within-individual, state-like fluctuations in these traits could be predicted by temporal shifts in behavioral signatures. For the participants who completed multiple sessions (n = 227), we computed the temporal difference scores for all raw behavioral variables by subtracting the values of the 1st session from those of the 2nd session. To directly compare static trait differences with dynamic state fluctuations along the exact same behavioral dimensions, we projected these longitudinal difference scores onto the principal component axes derived from the larger cross-sectional dataset (N = 593). This projection approach ensures that the resulting longitudinal components (ΔPCs) represent pure intra-individual movements within the identical sensorimotor latent space established in the cross-sectional analysis. To predict changes in questionnaire scores (ΔAQ and ΔSPQ), we constructed stepwise regression models using the seven ΔPCs while accounting for baseline regression effects. Time-invariant covariates (age, sex, device type) were purposefully excluded from this first-difference model, while the baseline questionnaire score from earlier session was included.

The optimized longitudinal model for ΔAQ (F(2, 224) = 9.76, p < 0.001, Adjusted R^2^ = 0.072, Figure 3b) revealed that, even after controlling for a strong baseline regression effect (β = −0.242 [−0.368, −0.115], t = −3.77, p < 0.001), temporal changes in overall adaptive responses (ΔPC2) significantly predicted changes in autistic traits (β = 0.143 [0.017, 0.270], t = 2.24, p = 0.026). Conversely, the optimized model for ΔSPQ (F(1, 225) = 17.0, p < 0.001, Adjusted R^2^ = 0.066, Figure 3b) identified only the baseline score (β = −0.265 [−0.391, −0.138], t = −4.12, p < 0.001), indicating no significant covariation with behavioral shifts. These longitudinal findings provide compelling evidence that while schizotypal time-varying state remains behaviorally static within individuals, fluctuations in autistic characteristics dynamically covary with shifts in sensorimotor adaptation over time.

## (5) Integration of questionnaire scores and their relationships to behavioral variables

As demonstrated earlier, the AQ and SPQ scores exhibited a substantial positive correlation in our sample (r = 0.60, Figure 1c). This inherent overlap presents a critical analytical challenge: a high score on either questionnaire might not exclusively represent trait-specific characteristics, but rather reflect a general severity of atypical psychiatric traits. To disentangle this general atypicality from the true phenotypic direction, we integrated the scores by computing their sum and difference after standardizing them using Z-transformations. Their sum represents general “Severity”—the overall magnitude of atypical traits—while their difference represents phenotypic “Specificity” (with positive values indicating an AQ-dominant profile and negative values indicating an SPQ-dominant profile). These newly derived dimensions were mathematically orthogonal, allowing us to isolate shared traits from distinct phenotypes.

Using these integrated scores, we applied the identical stepwise PCA-regression pipeline to determine their behavioral predictors. In the cross-sectional analysis, the optimized model predicting general Severity (F(2, 590) = 6.01, p = 0.003, Adjusted R^2^ = 0.017, Figure 4a) identified PC1 (β = 0.109 [0.029, 0.189], t = 2.66, p = 0.008) and age (β = −0.099 [−0.180, −0.019], t = −2.43, p = 0.015) as significant predictors. In contrast, when predicting phenotypic Specificity (F(3, 589) = 6.58, p < 0.001, Adjusted R^2^ = 0.028, Figure 4a), the model completely discarded PC1 and instead identified PC2 (β = 0.095 [0.015, 0.175], t = 2.34, p = 0.020), PC4 (β = −0.122 [−0.202, −0.043], t = −3.03, p = 0.003), and sex (β = −0.091 [−0.171, −0.012], t = −2.25, p = 0.025). This dissociation demonstrates that while generalized kinematic slowing and variability (PC1) reflect Severity, Specificity is selectively captured by overall adaptation magnitude (PC2) and perturbation-dependent adaptation coupled with initial planning (PC4). Thus, transforming overlapping AQ and SPQ scores into orthogonal Severity and Specificity dimensions resolves the confounding present in isolated analyses, cleanly separating basic motor control from sensorimotor adaptation.

**Figure 4.**
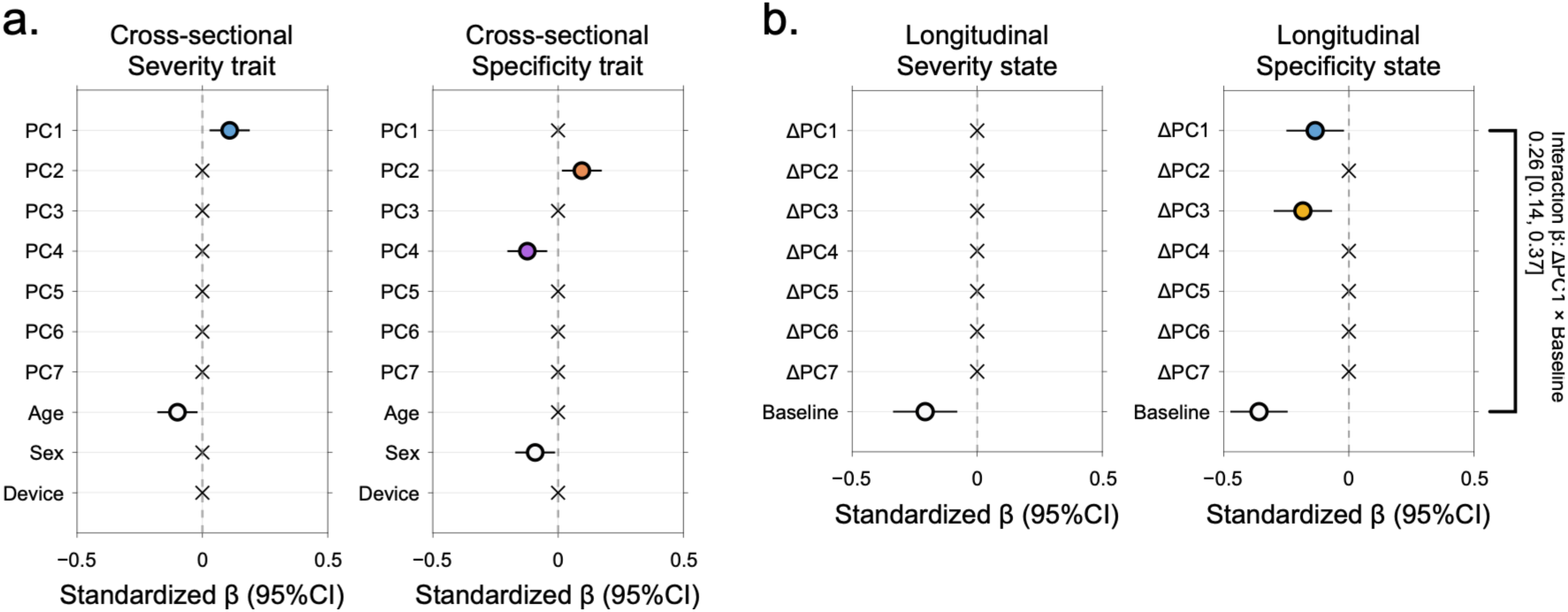
a, Coefficient plots for cross-sectional stepwise linear regression models predicting general Severity trait (Z_AQ_ + Z_SPQ_; left) and phenotypic Specificity trait (Z_AQ_ − Z_SPQ_; right) from the seven sensorimotor principal components (PC1–PC7) and covariates (Age, Sex, and Device). Circles and horizontal error bars represent standardized regression coefficients (β) and 95% confidence intervals (95% CI) for predictors retained by stepwise selection, whereas crosses indicate excluded predictors. Colored filled circles denote retained sensorimotor PCs (color-coded to match Figure 2f), and open circles denote retained covariates. Vertical dashed lines denote β = 0. b, Coefficient plots for longitudinal stepwise linear regression models predicting within-individual changes in general Severity state (ΔSeverity; left) and phenotypic Specificity state (ΔSpecificity; right) from changes in sensorimotor principal components (ΔPC1–ΔPC7) and baseline dimension scores (Baseline). In the Specificity state model, the retained ΔPC1 × Baseline interaction term is annotated alongside its standardized β and 95% CI. Formatting follows a.

Finally, we explored whether these integrated dimensions fluctuated dynamically within individuals. Applying the longitudinal stepwise regression framework to predict ΔSeverity and ΔSpecificity, we uncovered distinct temporal patterns. For ΔSeverity, the model (F(1, 225) = 10.2, p = 0.002, Adjusted R^2^ = 0.039, Figure 4b) identified only the baseline score (β = −0.208 [−0.337, −0.080], t = −3.19, p = 0.002), indicating that intra-individual fluctuations in general Severity do not systematically covary with behavioral changes. In contrast, the model predicting ΔSpecificity was highly robust (F(4, 222) = 19.1, p < 0.001, Adjusted R^2^ = 0.243, Figure 4b) and retained a select matrix of behavioral predictors alongside the baseline score (β = −0.359 [−0.473, −0.244], t = −6.17, p < 0.001). Specifically, state-like shifts toward a more autistic and less schizotypal phenotype over time were significantly predicted by a negative shift in ΔPC3 (β = −0.184 [−0.300, −0.067], t = −3.10, p = 0.002)—a dynamic that captures a distinct interaction between shortened initial feedforward planning and enhanced adaptation to large (45°) perturbations. This was further modulated by a highly significant interaction between temporal kinematic shifts (ΔPC1) and the baseline score (β = 0.257 [0.143, 0.371], t = 4.45, p < 0.001). These longitudinal findings reveal a marked temporal dissociation: whereas general Severity remained behaviorally static over time, phenotypic Specificity was state-sensitive and closely tracked by within-individual behavioral dynamics. Notably, unlike cross-sectional Specificity (driven by PC2 and PC4), longitudinal ΔSpecificity was governed by an orthogonal adaptation dimension (ΔPC3) and a baseline-dependent shift in motor control (ΔPC1), indicating that the behavioral mechanisms tracking within-individual state transitions diverge from those differentiating individuals statically, reflecting nonergodicity.

## Discussion

Can overlapping autistic and schizotypal traits be dissociated through basic sensorimotor behavior, and do these trait–behavior relationships extend beyond stable individual differences to dynamic, within-individual fluctuations over time? To address this question, we deployed an online visuomotor reaching task across both cross-sectional (N = 593) and longitudinal (n = 227) cohorts (Figure 1). Analytically, we combined principal component analysis (PCA) to extract noise-reduced latent motor features with an orthogonal transformation that derived general Severity and phenotypic Specificity from the standardized AQ and SPQ scores, linking these behavioral and psychometric dimensions through a unified stepwise regression framework. While analyzing the raw AQ and SPQ scores in isolation yielded asymmetric and partially masked behavioral associations due to their substantial overlap, this orthogonal integrative approach unmasked a clear functional and temporal dissociation: across individuals, generalized motor control reflected general Severity whereas error-dependent adaptation distinguished phenotypic Specificity (Figure 4a); within individuals, however, Severity remained behaviorally static, whereas state-like shifts in Specificity dynamically covaried with temporal changes in both error-dependent adaptation and baseline-modulated motor control (Figure 4b).

Our findings underscore the methodological utility and broader translational potential of scalable, web-based sensorimotor assessments (Figure 2). Recent large-scale online studies have established the validity of remote reaching paradigms for quantifying how biological and demographic attributes—such as age, sex/gender, and everyday experience—shape motor control and dissociable implicit versus explicit adaptation processes^41–43^. Extending this paradigm to psychological dimensions such as Severity and Specificity derived from AQ and SPQ scores, however, would present a fundamentally different challenge. Unlike chronological aging, which exerts direct and well-characterized biological effects on neuromuscular and central neural systems governing motor function^44–46^, subclinical psychiatric traits in the general population likely reflect more complex and distal neurobehavioral variations. Indeed, whereas a previous large-scale online study incorporating a broad array of demographic and experiential predictors accounted for approximately 8–12% of the variance in sensorimotor adaptation^41^, the cross-sectional associations observed here yielded substantially smaller effect sizes (Adjusted R^2^ = 0.017–0.028 for the integrated metrics). Crucially, shifting from between-individual comparisons to longitudinal within-individual tracking substantially enhanced explanatory power, accounting for nearly a quarter of the variance in ΔSpecificity (Adjusted R^2^ = 0.243). As highlighted in recent methodological guidelines for online behavioral research^47^, within-subject longitudinal designs would effectively cancel out stable hardware, environmental, and baseline individual differences that might otherwise dilute cross-sectional signals.

Examining the cross-sectional dissociation provides important insights into the neurobehavioral mechanisms distinguishing shared psychiatric vulnerability from spectrum-specific phenotypes. Specifically, general Severity was selectively predicted by PC1—which captures generalized kinematic slowing and elevated movement variability—whereas the Specificity model completely discarded PC1 and was instead governed by overall adaptation magnitude (PC2) and the error-size-dependent weighting of adaptation coupled with initial planning time (PC4) (Figure 4a). The selective link between PC1 and Severity aligns with clinical literature demonstrating that slower and more variable movements are pervasive across both ASD and SZ^15,17,19,20^. Rather than serving as a disorder-specific marker, generalized motor slowing and instability may therefore reflect a transdiagnostic signature of shared neurophysiological or genetic atypicality underlying both spectra^2–6^. Conversely, the phenotypic tilt between autistic and schizotypal profiles appears to be encoded in how the sensorimotor system processes and responds to prediction errors. In our Specificity model, a more autistic (relative to schizotypal) profile was associated with relatively preserved overall adaptation (higher PC2) alongside prolonged initial feedforward planning and a relative shift away from small-error (5°) toward large-error (45°) responses (lower PC4). Crucially, because Specificity captures the relative balance between the two spectra, this pattern is broadly consistent with distinct clinical accounts of each condition. For more schizotypal profiles, the reduction in overall adaptation (lower PC2) resonates with evidence that SZ involves impaired forward-model prediction and broad deficits across both implicit and explicit components of sensorimotor adaptation^18,21^. In contrast, for more autistic profiles, the relative reduction in small-error (5°) responses coupled with prolonged planning and stronger large-error (45°) adjustments (lower PC4) is consistent with accounts proposing that ASD involves reduced weighting of visual sensory prediction errors^12–14^. Together, these cross-sectional findings suggest that decomposing overlapping questionnaire scores into orthogonal dimensions can effectively separate non-specific motor control deficits from the distinct error-processing strategies that differentiate autistic and schizotypal tendencies.

Extending our framework longitudinally revealed a striking temporal dissociation between static trait stability and dynamic state-like fluctuations. Although AQ and SPQ scores showed high test–retest consistency over the ∼5-month interval (r = 0.81 and 0.77, respectively, Figure 1d), they also exhibited substantial within-individual variability. Critically, temporal changes in general Severity (ΔSeverity) were predicted solely by baseline scores and did not systematically covary with behavioral shifts (Figure 4b), suggesting that overall psychiatric vulnerability may behave as a relatively stable, trait-like dimension. In sharp contrast, within-individual shifts in phenotypic direction (ΔSpecificity) were robustly tracked by behavioral dynamics (Adjusted R^2^ = 0.243, Figure 4b). Specifically, shifts toward a more autistic (and less schizotypal) state were associated with a negative shift in ΔPC3—reflecting shortened initial feedforward planning coupled with enhanced adaptive responses to large (45°) perturbations—as well as a pronounced interaction between temporal kinematic shifts (ΔPC1) and the individual’s baseline score. This state-sensitivity aligns with clinical evidence showing that motor-related features traditionally regarded as stable traits, such as neurological soft signs, can fluctuate alongside symptom states over time^28^.

Moreover, the observation that cross-sectional Specificity was linked to PC2 and PC4 whereas longitudinal ΔSpecificity was driven by ΔPC3 and baseline-modulated ΔPC1 raises an intriguing possibility: the sensorimotor mechanisms differentiating individuals statically may not be identical to those governing dynamic state transitions within the same person. This divergence can be naturally understood through the lens of nonergodicity—a fundamental challenge increasingly recognized across psychology, cognitive neuroscience, and psychiatry^48–51^. For between-individual associations to generalize validly to within-individual processes, a system must satisfy strict assumptions of homogeneity (all individuals follow the same statistical model) and stationarity (statistical properties remain invariant over time). When these assumptions fail, group-level patterns may not only fail to capture individual-level dynamics but can even diverge from or reverse them, as recently demonstrated in large-scale neurocognitive analyses of cognitive control^51^. Our findings provide two direct manifestations of such nonergodicity. First, because the longitudinal shifts were projected onto the exact same PCA space derived from the cross-sectional cohort, the fact that static Specificity was governed by PC2 and PC4 whereas dynamic ΔSpecificity was tracked by ΔPC3 means that between-individual and within-individual variations operate along mathematically orthogonal behavioral dimensions. Second, the significant ΔPC1 × Baseline interaction directly illustrates a violation of homogeneity: changes in general motor stability would not exert a uniform effect across all individuals, but could instead modulate phenotypic balance differently depending on an individual’s baseline score. Consequently, extrapolating cross-sectional trait–behavior mappings to infer how an individual’s psychological state evolves over time could be misleading. Conducting independent, within-individual longitudinal investigations is therefore essential—not only to accurately characterize the dynamic mechanisms underlying neurobehavioral fluctuations, but also to establish a rigorous foundation for personalized mental health monitoring and intervention^50,51^.

From a societal and public health perspective, the sensitivity of our longitudinal framework to intra-individual state shifts may hold substantial significance: by leveraging brief, objective, and low-burden motor tasks accessible from personal devices, this approach could lay the foundational groundwork for scalable digital phenotyping technologies aimed at continuously monitoring, maintaining, and promoting individual mental health in everyday life^52,53^. Ultimately, acquiring large-scale cross-sectional benchmarks alongside dense, longitudinal behavioral data could advance preventive mental health by enabling the early detection of subtle neurobehavioral shifts before they escalate into clinical impairment. To translate this proof-of-concept into robust preventive applications, however, two key limitations of the present study must be addressed. First, because our cohort consisted exclusively of non-clinical participants assessed via self-report questionnaires (AQ and SPQ), the restricted range of subclinical traits and subjective reporting noise likely contributed to the modest cross-sectional effect sizes observed here. Extending this orthogonal framework to high-risk and clinically diagnosed ASD and SZ populations—ideally alongside clinician-administered evaluations—will be essential to validate its utility for early risk stratification and clinical monitoring. Second, given the observational nature of our design, the present findings cannot establish causal directionality; it remains to be determined whether shifts in sensorimotor signatures directly reflect altered predictive processing that drives psychological state changes, or whether both covary in response to shared upstream factors such as physiological stress or neuromodulatory fluctuations. Future high-frequency longitudinal and interventional studies integrating physiological and contextual measures will be crucial to clarify these causal pathways and pave the way for personalized, preventive interventions.

## Methods

### Participants

We recruited 612 healthy participants (268 males, 333 females, and 11 others, ages 18 to 69) who were fluent in Japanese, as the behavioral task instructions and questionnaires were presented in Japanese. To enable the longitudinal analysis, we invited participants to complete follow-up sessions at least 3 weeks after their initial participation. Of the original cohort, 222 participants (80 males, 137 females, and 5 others, ages 18 to 69) completed two sessions, and 13 participants (7 males and 6 females, ages 20 to 54) completed three sessions. Specifically, the interval between the first and second sessions was 153 ± 1.36 days (mean ± SEM; n = 235). Because the study was conducted entirely online, physical written consent could not be collected. Instead, we obtained electronic informed consent, with the instruction document explicitly stating that proceeding to the experiment constituted consent to the experimental protocol. All experimental procedures were approved by the research ethics committee of The University of Tokyo (Approval No. 23-588) prior to data collection.

### Experimental Procedure

To maintain confidentiality, participants were identified by unique IDs. Although we securely stored an ID-to-subject lookup table, all data collection and subsequent analyses were linked exclusively to these unique IDs. Participants were required to enter their IDs when completing each of the three experimental stages: (1) the online behavioral task, (2) the questionnaires, and (3) the post-hoc surveys. Participants were instructed to complete these stages sequentially within a 24-hour period. To ensure a tight temporal correspondence between behavioral performance and autistic and schizotypal traits, we strictly monitored the elapsed time between the behavioral task and the questionnaires, with a mean interval of 31.2 ± 4.56 hours. Furthermore, because the questionnaires asked participants to reflect on their experiences and tendencies over the past month, the self-reported scores inherently encompassed the exact timeframe of the behavioral experiment. Upon completion, participants received monetary compensation, which included a base payment and an additional performance-based reward related to the behavioral task (detailed below).

#### (1) Online behavioral task: a reaching task with visuomotor rotation

Participants completed the behavioral task on their personal computers. Given the online nature of the experiment, we assumed that most participants performed the task in their own home environments. The task was programmed using PsychoPy (version 2024.1.4^54^) and hosted on the Pavlovia server (https://pavlovia.org/). The session began with an instructional video explaining the experimental protocol. Participants then reported the type of input device they were using (mouse: 56.05%, touchpad: 43.14%, other: 0.82% of 612 participants). Following this, they completed a practice block without any visuomotor rotation to familiarize themselves with the task. Once participants felt they understood the task requirements, they could advance to the main experiment at their own pace.

During the task, participants controlled a screen cursor linked to their input device movements. Each trial began with the participant holding the cursor at a central starting position. After a delay randomly drawn from a uniform distribution between 0.5 and 1.5 seconds, a target appeared straight ahead, requiring a forward reaching movement. Participants were instructed to reach the target within 1.5 seconds of its appearance. To encourage task engagement, participants earned an additional reward of 1 JPY per trial if they met this time constraint. Trials that exceeded the 1.5-second limit yielded no additional reward (a strict timeout was enforced at 6.0 seconds). These performance-based bonuses were added to their base compensation.

To assess motor adaptation, the cursor motion was perturbed using a visuomotor rotation, which shifted the cursor trajectory either clockwise (CW, positive) or counter-clockwise (CCW, negative) relative to the actual hand movement originating from the start position. A visuomotor rotation was applied on every trial. The magnitude and direction of the rotation were randomly selected from seven possible angles: ±45°, ±15°, ±5°, or 0°. These seven rotation angles were presented in a randomized order, each occurring five times per set. Participants completed a total of 10 sets. Short breaks were provided between sets, and participants could initiate the subsequent set at their own pace. Trial-specific information, including the current trial number, set number, accumulated reward, and number of timeouts, was continuously displayed at the bottom of the screen.

Upon completion of all trials, the Pavlovia server automatically recorded the trial-level data and time-series cursor trajectories. Because the data sampling rate was tied to the display refresh rate of each participant’s monitor, it was approximately 60 Hz for the majority of the sample. Consequently, display scaling, including device-to-cursor sensitivity and the visual sizes of the cursor and target, varied depending on the participants’ specific hardware setups.

#### (2) Questionnaires: AQ, SPQ, and WHODAS 2.0

Participants completed three questionnaires: the Autism-Spectrum Quotient (AQ^29^), the Schizotypal Personality Questionnaire (SPQ^31^), and the World Health Organization Disability Assessment Schedule 2.0 (WHODAS 2.0^55^). Importantly, the AQ and SPQ were utilized in this study as dimensional scales to measure the continuous spectrum of specific traits and tendencies within a general, non-clinical population, rather than as diagnostic tools for clinical disorders. The AQ consists of 50 items rated on a 4-point scale (“Definitely agree”, “Slightly agree”, “Slightly disagree”, or “Definitely disagree”). In contrast, the SPQ consists of 74 items rated on a 2-point scale (“Yes” or “No”). In the present study sample, Cronbach’s α was 0.81 for the AQ and 0.93 for the SPQ, indicating robust internal consistency. The WHODAS 2.0 was originally administered to broadly assess general life functioning for exploratory purposes. However, because the specific focus of the present study is the relationship between behavioral features, including motor control and adaptation, and autistic or schizotypal traits, the disability scores fall outside our primary scope and are not analyzed here. Nevertheless, demographic and participant characteristic items extracted from this scale are summarized in Figure 1b.

The Japanese versions of these questionnaires (AQ^30^, SPQ^32^, WHODAS 2.0^56^) were administered online via Google Forms. Because all questionnaire items were set as mandatory fields, the dataset contained no missing values. Participants were instructed to answer the questions based on their experiences and tendencies over the past month. To minimize potential order effects, the presentation order of the questionnaires was counterbalanced across participants.

#### (3) Post-hoc surveys

The post-experiment survey included a five-star rating of the overall experimental experience, as well as questions regarding handedness and self-reported medical histories (including eye, motor, psychiatric, and neurological disorders). Handedness was recorded to document participant demographic characteristics, and the five-star evaluation was collected to monitor general task engagement and the online user experience (Figure 1b).

### Data analysis

#### (1) Participant screening and exclusion

To ensure data quality and analytical consistency, we applied specific exclusion criteria at the participant level. In the present analysis, we excluded individuals who had missing data for key kinematic variables (i.e., adaptive responses to the 45°, 15°, and 5° perturbations, mean reaction time, and mean movement time; N = 3). Furthermore, to maintain consistency in the categorical predictors used in our statistical models, we excluded participants who reported their sex as “Other” (N = 11) or indicated using an “Other” device type (N = 5). Following these screening procedures, the final sample size used for all subsequent analyses was N = 593.

#### (2) Kinematic data processing and behavioral metrics

We recorded the time-series cursor trajectories and smoothed them using a fourth-order Butterworth filter with a cutoff frequency of 10 Hz. To isolate feedforward motor planning from subsequent online visual corrections, we evaluated the movement direction at the spatial midpoint of the target distance. For each perturbation size, we quantified the adaptive response as the difference in movement direction between the immediately subsequent trial and the preceding trial. We identified and excluded outlier adaptive responses falling outside three times the interquartile range (IQR) for each perturbation condition. Following this outlier removal, we computed the mean adaptive response within each participant for each perturbation size.

To further characterize general movement behaviors, we computed the duration of two distinct movement phases: the early-phase time (EPT) and the late-phase time (LPT). We defined EPT as the time interval from the go cue to the cursor reaching the spatial midpoint of the target distance. In online environments, determining the exact movement onset using a velocity threshold is highly susceptible to device-specific sampling noise. Therefore, we operationally utilized the spatial midpoint as a robust landmark. Importantly, because this EPT metric encompasses the initial motor planning phase (from the go cue to physical movement initiation), the actual physical execution time required to reach the midpoint is substantially shorter than the total EPT. This short duration would effectively preclude meaningful visual feedback corrections, meaning that EPT in our paradigm primarily reflects feedforward motor planning and early execution.

Following this initial phase, LPT was defined as the time elapsed from the spatial midpoint to the target hit. Because a visuomotor rotation was applied on every trial, LPT strongly reflects the feedback-driven online corrections required to reach the target accurately. Finally, we excluded outlier trials for both EPT and LPT using the identical three-IQR criterion. We subsequently calculated the mean and the coefficient of variation (CV) for these metrics across all valid trials in each session, regardless of the specific perturbation sizes applied.

#### (3) Questionnaire scoring and integration

For the AQ, responses were binarized to calculate the total score. After adjusting for items requiring reverse scoring, responses indicating autistic traits (“Definitely agree” or “Slightly agree” for standard items, and “Definitely disagree” or “Slightly disagree” for reverse items) were assigned 1 point. All other responses were assigned 0 points, yielding a maximum possible score of 50. For the SPQ, responses indicative of schizotypal traits (“Yes”) was assigned 1 point, and “No” responses were assigned 0 points, yielding a maximum possible score of 74. Consequently, higher total scores on the AQ and SPQ reflect greater degrees of autistic and schizotypal traits, respectively. For the purpose of this study, we calculated and utilized only the total scores for both the AQ and SPQ, rather than evaluating their respective subscales. This approach was chosen because aggregating a larger number of items effectively averages out measurement noise, thereby yielding more robust and reliable trait estimates.

Because the AQ and SPQ utilize different scoring scales and have different maximum values, we standardized the total scores into Z scores based on the mean and standard deviation of the current participant cohort. To investigate both the combined expression and the specific directional bias of these traits, we integrated these standardized scores into two secondary metrics. We defined “Severity” as the simple sum of the standardized AQ and SPQ scores, which represents the overall magnitude of the measured traits for each individual. Additionally, we defined “Specificity” as the simple difference between the standardized scores (calculated as the AQ Z score minus the SPQ Z score). By utilizing the unweighted sum and difference of these Z scores, we inherently evaluated a one-standard-deviation fluctuation in the AQ as mathematically equivalent to a one-standard-deviation fluctuation in the SPQ. This Specificity metric captures the dominant phenotypic direction, indicating whether an individual’s trait profile leans more toward the autistic or the schizotypal spectrum.

#### (4) Statistical analyses linking autistic and schizotypal traits and behavioral profiles

To comprehensively investigate the relationships between autistic and schizotypal traits and behavioral signatures, we employed a unified stepwise PCA-regression pipeline for both cross-sectional and longitudinal data. To ensure that the estimated coefficients directly reflect effect sizes and are equitably comparable across predictors of varying scales, all continuous input and response variables were Z-scored before model construction.

Given the high-dimensional and intercorrelated nature of the raw kinematic variables, we utilized principal component analysis (PCA) as a foundational step. The primary motivation for applying PCA was to transform the highly correlated behavioral metrics into a set of orthogonal (linearly independent) principal components. This transformation not only reduces the dimensionality of the dataset to prevent overfitting in subsequent regression models, but also eliminates multicollinearity among the behavioral predictors. Crucially, it enables the extraction of interpretable latent sensorimotor strategies, thereby decomposing the complex behavioral data into distinct features of basic motor control and error-dependent adaptation.

For the cross-sectional analysis, we constructed multiple linear regression models to predict individual questionnaire scores (AQ and SPQ). Candidate predictors included the principal components (PC1–PC7) extracted from the raw behavioral variables, along with demographic characteristics (age, sex, and device type) as fixed covariates. A stepwise selection procedure was utilized to identify the optimized model that best predicted the trait variance. Furthermore, we applied this identical stepwise regression pipeline to the integrated metrics, Severity and Specificity. By mathematical definition, the orthogonal PCs possess Variance Inflation Factors (VIF) equal to 1, ensuring no collinearity among the behavioral metrics themselves. However, because the inclusion of demographic characteristics could potentially introduce collinearity, we verified that the VIF for all retained predictors in the final models remained well below the standard threshold (maximum VIF = 1.39), confirming the absence of severe multicollinearity.

For the longitudinal analysis, we focused on within-individual state fluctuations. For participants who completed multiple experimental sessions (n = 227), we focused on their first two sessions to evaluate longitudinal changes. We computed the temporal difference scores (Δ) for all behavioral and psychometric dimensions by subtracting the values of the first session from those of the second session. To ensure the maximum stability and reliability of the latent behavioral dimensions, we projected the longitudinal data onto the robust PCA space derived from the large cross-sectional cohort (N = 593). Specifically, we applied the exact cross-sectional PCA coefficients to calculate the temporal shifts in sensorimotor profiles (ΔPCs). We then applied a longitudinal stepwise regression framework to predict state-like shifts in both the raw traits (ΔAQ and ΔSPQ) and the integrated traits (ΔSeverity and ΔSpecificity). In these models, candidate predictors included the ΔPCs, the individual’s baseline score (scores from the first session), and we explicitly investigated their interaction terms (i.e., ΔPCs × baseline score) to account for baseline-dependent modulation.

Although a formal a priori power analysis was not conducted, the target sample size was determined based on our maximum recruitment capacity during a predefined data collection period to maximize statistical power. Importantly, our final cross-sectional sample size (N = 593) vastly exceeds the standard recommended heuristic for multiple regression models (which requires a minimum of 10 to 15 observations per predictor variable). Given the 10 candidate predictors (7 PCs and 3 demographic covariates) in our initial full models, this robust sample size ensures that our statistical models are sufficiently powered to detect meaningful relationships. The significance level for all statistical tests was set at p = 0.05.

## Data Availability

The anonymized data and analysis code supporting the findings of this study are available from the corresponding author upon reasonable request.

## Acknowledgments

We thank Yusuke Kawabe, Asako Munakata, and Wei-Po Wu for helping to organize experiments. We thank members of the Daichi Nozaki laboratory for the helpful discussions. This work was supported by JST/PRESTO (JPMJPR23S8) to TH.

## Author contributions

T.H. and C.H. designed the experiments. T.H. performed the experiments. T.H. and C.H. analyzed the data. T.H. and C.H. wrote the paper.

---

**Supplementary Figure 1.**
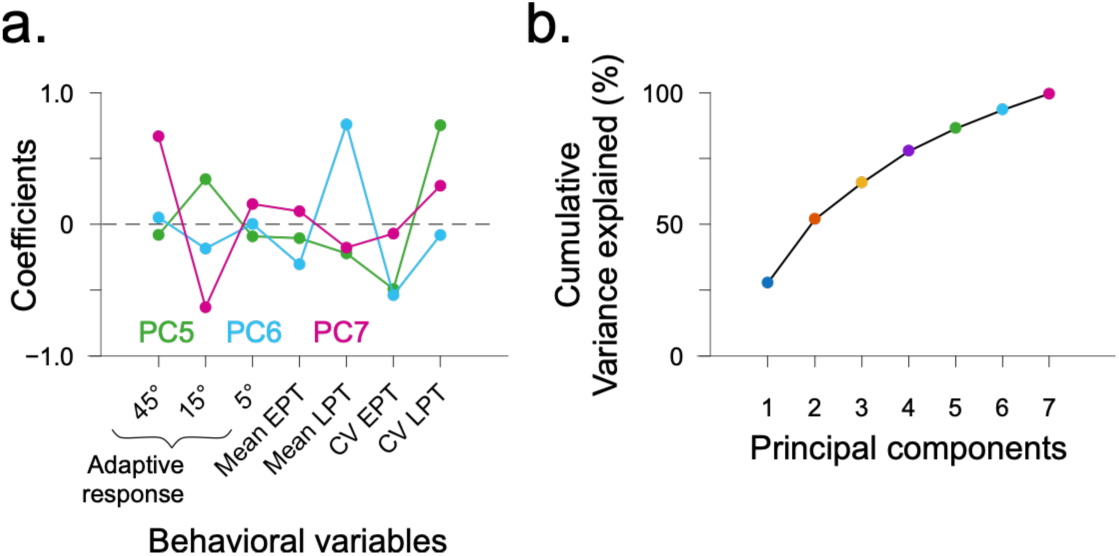
a, PCA loadings (coefficients) of the remaining three principal components (PC5–PC7) across the seven behavioral variables: adaptive responses (45^∘^, 15^∘^, and 5^∘^), mean early and late phase times (Mean EPT, Mean LPT), and their coefficients of variation (CV EPT, CV LPT). Formatting follows Figure 2f. b, Cumulative percentage of variance explained across all seven principal components (PC1–PC7). Marker colors correspond to the respective principal components shown in Figure 2f (PC1–PC4) and Supplementary Figure 1a (PC5–PC7).

